# From maternal proximity to independent sleep: how do mother-child sleeping arrangements and their determinants vary across the first decade of life?

**DOI:** 10.64898/2026.12.28.26371594

**Authors:** Natalia Schwarzkopf, Mayda Rivas, Florencia Peña, Andrea Devera, Pablo Torterolo, Luciana Benedetto

## Abstract

**Background:** Where children sleep in relation to their mother is influenced by child age and sociocultural factors, varying across countries. While most studies focus on infancy and Western countries, little is known about sleeping arrangements in older children and in other cultural regions. We aim to describe the evolution of mother-child sleeping arrangements and their determinants throughout the first 10 years of life in an urban population in Uruguay, a Latin American country with strong European influence.

**Methods:** A cross-sectional online survey was conducted among 1,189 mothers of children aged 0-10 years. Mother-child sleeping arrangements, family nighttime dynamics, sociodemographic characteristics and maternal and child sleeping characteristics were assessed. Chi-square tests and adjusted pairwise comparisons examined differences across age groups. Logistic regression models identified factors associated with sleeping arrangements.

**Results:** Sleep location differed significantly across age groups, χ² (16, N = 1189) = 405.11, p < 0.001, Cramer’s V = 0.413. Room-sharing predominated during early infancy (64.9% at 0-5 months), whereas bed-sharing exhibited a non-linear age-related pattern, peaking at 18-23 months (54.7%). Solitary sleeping increased with age, becoming predominant from 3 years (64.7%) onward. Most associated variables varied by child age: maternal sleep quality predicted sleeping arrangements primarily among preschoolers, but also among toddlers, whereas family composition was associated with sleeping arrangements among preschool and school-aged children. However, maternal activities after the child’s sleep onset and methods to resettle the child after nighttime awakenings were associated with sleeping arrangements throughout childhood.

**Conclusions:** Overall findings suggest a developmental transition from parental proximity-based sleeping arrangements toward independent sleep across childhood, emphasizing the importance of considering developmental stage. This study provides the first Latin American data on sleeping arrangements over the first decade of life with novel evidence on how maternal, child, and family characteristics shape sleeping arrangements across childhood.

## 1. Introduction

For most of human existence, mothers and their children have shared the same sleeping surface, known today as bed-sharing (BS), representing the specie-typical developmental microenvironment and being the usual sleeping arrangement in most parts of the world [1, 2]. However, changes in sleep practices over the past century have made BS more of an option than a necessity for the survival of children [3].

Sleeping arrangements are shaped by physiological and psychological development related to the biological age of the child [4, 5]. However, most literature in this area is focused on the first years of life with few reports addressing the topic beyond this age [6]. Besides, it is not possible to generalize where children sleep according to their age, as this characteristic depends on a complex interplay of individual and sociocultural differences, where sleeping arrangements in infants, toddlers and preschool-aged children vary considerably across different regions [5, 7]. However, most studies were conducted in Western societies, which is not representative of other regions of the world [5]. While in many Western countries most families aim for the child to sleep alone [8], a child sleeping alone is considered unkind in many other societies [1, 2].

The literature on sleeping arrangements in Latin American countries is scare and mainly describes the first year of life [9–11]: the prevalence of BS in early infancy is approximately of 50 % in two Brazilian populations [10, 12], while at the same developmental stage, room-sharing (RS) was the most prevalent sleeping arrangement in populations from Argentina and Chile, without reporting BS [13].

Uruguay is a Latin American country whose population is predominantly of European ancestry (autosomal contributions: 77% European, 14% Native American, and 9% African ancestry) [14]. However, Uruguayan national culture and identity have historically been conceptualized as predominantly European-oriented, strongly influenced by Spanish and Italian immigration [15, 16] with some cultural differences within the region [17]. Although in Uruguay there is one study that has reported the prevalence of BS during the first year of life [11], it is unknown how different sleeping arrangements vary across childhood in this population, or which sociocultural factors are associated with them. Characterizing these patterns may help determine whether sleeping arrangements in Uruguay resemble those previously described in Western populations or in other Latin American regions.

The aim of the present study was to describe mother-child sleeping arrangements across the first decade of life in an urban Uruguayan population and to examine the factors associated with these arrangements.

## 2. Methods

### 2.1. Participants

Mothers (n = 1,189) of children aged 0 to 10 years participated in this study. We decided not to use any exclusion criteria for either mothers or children in order to include the entire population [18].

### 2.2. Study design

An anonymous online survey with a cross-sectional quantitative design assessed mothers’ usual sleep habits and practices over the last month. This analysis is part of a larger study of maternal sleep, nocturnal family dynamics and sociocultural variables, using the same cohort as previously reported [19].

### 2.3. Protocol

The current article was conducted according to the principles of the Declaration of Helsinki and approved by the Ethics Committee of the School of Medicine, Universidad de la República, Uruguay (N° 070153-000023-22).

Data were gathered from December 2022 to June 2023 from Uruguayan population. The link to complete the questionnaire was available (together with information about the project) on social media (Twitter, Instagram and Facebook) and was also sent to a list of personal contacts to invite mothers to complete it.

### 2.4. Measures

The initial questions were related to sociodemographic information, including maternal age and education, paid working hours, and family composition (nuclear family, single-mother family and extended family), number of children, child’s age and biological sex. Additionally, the type of feeding was asked.

#### 2.4.1. Family nocturnal dynamics

Then, questions were focused on the most usual nocturnal family dynamics during the past month: child’s sleeping arrangement (the child sharing the same surface with the mother (BS), sharing the room with the mother (RS), or the child sleeping alone [solitary sleeping, SS]), the number and duration of the child’s nighttime awakenings, nighttime caregiving (exclusively maternal, equally or partially shared with another adult), nighttime resettling methods, maternal activities after child sleep onset, and maternal naps.

#### 2.4.2. Subjective maternal sleep quality

Maternal sleep quality during the previous month was assessed with the Pittsburgh Sleep Quality Index (PSQI) [19]. Scores ≤5 indicated good sleep quality; poor sleep quality was categorized as mild (6-9), moderate (10-13), or severe (14-21), similar to [20].

### 2.5. Data analysis

For the descriptive analysis of age-related sleeping arrangements (BS, RS and SS), families were grouped into nine categories according to the age of the child: 0-5-month (n = 154), 6-11-month (n = 162), 12-17-month (n = 152), 18-23-month (n = 106), 2-year (n = 152), 3-year (n = 102), 4-5-year (n = 138), 6-7-year (n = 114), and 8-10-year group (n = 109). To facilitate the interpretation of the variables associated with the different sleeping arrangements, we regrouped the families into five groups: a) 0-5-month (n=149); b) 6-11-month (n=162); c) 1-2-year (toddlers; n=410); d) 3-5-year (preschoolers, n=240); e) 6-10-year (school-aged children, n=223). For this latter analysis, as SS was reported only by 5 families (3.2%) in the 0-5-month group, these families were excluded from this analysis.

### 2.6. Statistical analysis

An initial descriptive analysis of the variation in sleeping arrangements during the first decade of life was performed. Demographic data were presented as medians and interquartile ranges (Q1-Q3), as they were not normally distributed (Kolmogorov-Smirnov test, p < 0.05).

To determine whether children´s age affected the distribution of sleeping arrangements, a Chi-square test was used to analyze significant differences among groups. Adjusted standardized residuals was used to identified frequencies significantly above or below expected values within each age group (absolute values > 2.58, p < 0.01) [21]. Additionally, to determine which proportions of sleeping arrangements differed between specific age groups pairwise comparisons of column proportions between age groups were performed for each sleeping arrangement, with p-values adjusted using the Bonferroni method [22].

Variables associated with sleeping arrangements were analyzed using multinomial logistic regression models for all groups except for the 0-5-month group, for which we used a binomial logistic regression model. For all logistic regression models, the reference category for the dependent variable was BS. Independent variables (and their corresponding categories for discrete variables) were: 1) mother´s age; 2) maximum level of education completed (school/high school or college); 3) number of paid working hours; 4) family composition (nuclear, single-mother or extended family); 5) number of children; 6) maternal sleep quality (good [PSQI ≤ 5], mildly poor [PSQI 6-9], moderately poor [PSQI 10-13], severely poor [PSQI 14-21]); 7) maternal naps (never taking naps, sometimes, frequently, always); 8) maternal activities after child sleep onset (leisure, paid work, household chores, sleep); 9) nighttime caregiving of the child (no nighttime awakenings, partially shared, equally shared, exclusively by the mother); 10) number of the child’s nocturnal awakenings; 11) nighttime awakening duration (> 30 min, 11-30 min, 5-10 min, < 5 min, no nighttime awakenings); 12) nighttime awakenings resettling methods (for the 0-2-year age groups: self-soothing or no nighttime awakenings, with verbal reassurance, with physical contact, feeding; for the 3-10-year age groups: without nighttime awakenings, with verbal reassurance, with physical contact, self-soothing); 13) the child’s biological sex (female or male). Type of feeding was also included in the analysis of the 6-11-month group (formula + solid food, breastfeeding + solid food) and in the 1-2-year group (solid food or breastfeeding + solid food). The reference category for each variable is indicated in Table 3 and in Supplementary Tables.

In the 0-5-month group, most families were nuclear families (96.6%); mothers using exclusive formula feeding were scarce (3.3%), most children conciliate their sleep by breastfeeding (86%), and most mothers are in maternity leave. Thus, family composition, type of feeding, nighttime awakenings resettling methods and paid working hours were excluded from the analysis in this group.

In the 6-11-month group, most families were nuclear families (93.8); thus, family composition was excluded from the analysis.

For all analyses, the null hypothesis was rejected when p < 0.05.

## 3. Results

Sociodemographic characteristics are presented in Table 1 (for additional details, see [19]). Among mothers of children aged 0-23 months, breastfeeding was highly prevalent.

**Table 1.** Sociodemographic data of the study population.

| **Demographic variables** |  |
|---|---|
|  | **Mdn (Q1-Q3)** |
| **Maternal age (years)** |  |
|  | 37 (33-40) |
| **Number of children** |  |
|  | 1 (1-2) |
|  | **n (%)** |
| **Place of residence** |  |
| Montevideo (capital city) | 755 (63.5) |
| Rest of the country | 434 (36.5) |
| **Child sex** |  |
| Female | 591 (49.7) |
| Male | 598 (50.3) |
| **Highest education level completed** |  |
| Elementary school | 40 (3.4) |
| High school | 326 (27.4) |
| College | 823(69.2) |
| **Employment status** |  |
| Full or part-time | 1081 (90.9) |
| Not employed | 108 (9.1) |
| **Working Hours** |  |
| ≤ 8 hours per day | 611 (51.4) |
| > 8 hours per day | 578 (48.6) |
| **Family composition** |  |
| Nuclear family | 1003 (84.4) |
| Single-mother family | 134 (11.3) |
| Extended family | 52 (4.4) |
| **Parity** |  |
| Primiparous | 647 (54.4) |
| Multiparous | 542 (45.6) |
| **Mode of delivery** |  |
| Vaginal delivery | 492 (41.4) |
| Cesarean section | 697 (58.6) |
| **Type of infant feeding**\* |  |
| Exclusive breastfeeding | 99 (17.3) |
| Exclusive formula feeding | 5 (0.9) |
| Breastfeeding + formula feeding | 50 (8.7) |
| Solid food + formula feeding | 18 (3.1) |
| Solid food + breastfeeding | 372 (64.8) |
| Solid food | 30 (5.2) |
| **Sleep arrangement** |  |
| Solitary sleeping | 467 (39.3) |
| Room-sharing | 303 (25.5) |
| Bed-sharing | 419 (35.2) |

Data are presented as number and percentage (n, %) or median (Mdn) and quartiles 1 and 3 (Q1-Q3). (\*) This variable includes only the children aged between 0 and 23 months (n= 574).

### 3.1. Age-related patterns of sleeping arrangements

The distribution of sleeping arrangements differed significantly across age groups (χ²(16, N = 1189) = 405.11, p < 0.001; Cramér’s V = 0.413).

As illustrated in Figure 1, sleeping arrangements exhibited distinct age-related patterns throughout the first decade of life. RS predominated during early infancy and generally decreased with age, whereas SS became increasingly prevalent, emerging as the predominant sleeping arrangement from 3 years of age onward. Besides, BS exhibited a non-linear pattern, with its highest prevalence at 18-23 months, followed by an overall decline across older age groups.

**Figure 1.**
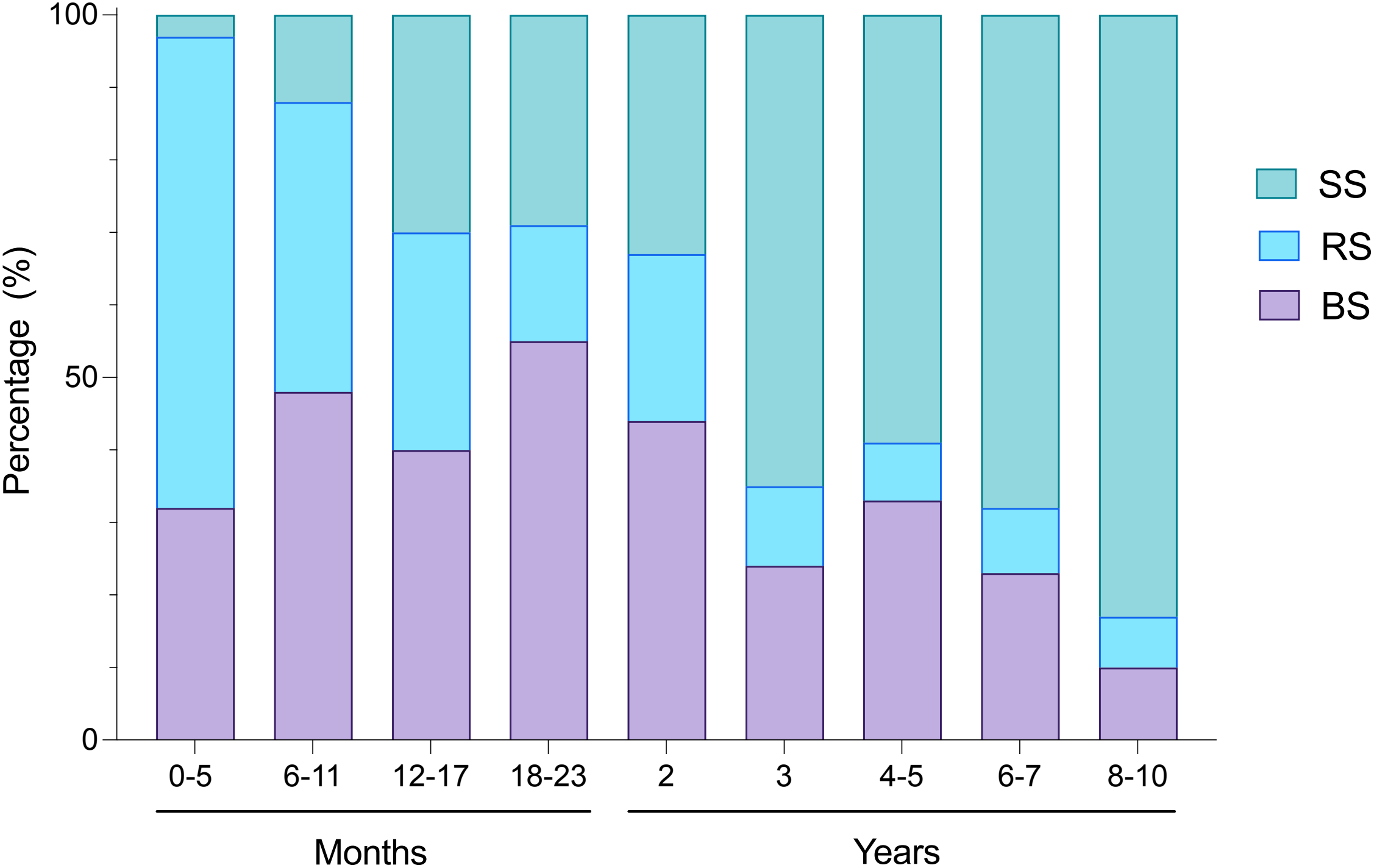
Global distribution of sleeping arrangements across different ages of the children across the first ten years of life grouped into 9 categories. Bars represent the percentage of families practicing bed-sharing (BS), room-sharing (RS) and solitary sleeping (SS).

When adjusted standardized residuals and pairwise comparisons of column proportions were performed (see Table 2), we observed that BS was overrepresented at 6-11 and 18-23 months. Its prevalence peaked at 18-23 months, with significantly higher proportions than those observed in the youngest age group and in all age groups from 3 years onward. Besides, BS was underrepresented at 3, 6-7, and 8-10 years, reaching its lowest prevalence in the oldest group, being significantly less frequent than in most other age groups.

**Table 2.** Distribution of sleep location across age groups.

| **Age group** | **Bed-sharing** |  |  | **Room-sharing** |  |  | **Solitary sleeping** |  |  |
|  | **n (%)** | Adj. SR. | **Bonferroni** | **n (%)** | Adj. SR | **Bonferroni** | **n (%)** | Adj. SR | **Bonferroni** |
|---|---|---|---|---|---|---|---|---|---|
| 0-5 mo (A) | 49 (31.8) | -1.0 | I | 100 (64.9) | **12.0** | B C D E F G H I | 5 (3.2) | **-9.8** |  |
| 6-11 mo (B) | 77 (47.5) | **3.5** | F H I | 64 (39.5) | **4.4** | D F G H I | 21 (13.0) | **-7.4** |  |
| 12-17 mo (C) | 61 (40.1) | 1.4 | I | 45 (29.6) | 1.2 |  | 46 (30.3) | -2.4 | A B |
| 18-23 mo (D) | 58 (54.7) | **4.4** | A F G H I | 17 (16.0) | -2.3 | G I | 31 (29.2) | -2.2 | A B |
| 2 y (E) | 66 (43.4) | 2.3 | F H I | 36 (23.7) | -0.5 |  | 50 (32.9) | -1.7 | A B |
| 3 y (F) | 24 (23.5) | **-2.6** |  | 12 (11.8) | **-3.3** |  | 66 (64.7) | **5.5** | A B C D E |
| 4-5 y (G) | 46 (33.3) | -0.5 | I | 11 (8.0) | **-5.0** |  | 81 (58.7) | **5.0** | A B C D E |
| 6-7 y (H) | 27 (23.7) | **-2.7** |  | 10 (8.8) | **-4.3** |  | 77 (67.5) | **6.5** | A B C D E |
| 8-10 y (I) | 11 (10.1) | **-5.8** |  | 8 (7.3) | **-4.6** |  | 90 (82.6) | **9.7** | A B C D E G |

Values are presented as n (%) with adjusted standardized residuals (Adj. SR). Residuals with \|z\| > 2.58 were considered statistically significant (p < 0.01) and are indicated by bold numbers. Positive residuals indicate observed frequencies higher than expected; negative residuals indicate observed frequencies lower than expected. Statistical significance between groups using pairwise comparisons of column proportions with Bonferroni correction are indicated by capital letters. Overall association: χ<sup>2</sup>(16, N = 1189) = 405.11, p < 0.001; Cramer’s V = 0.413.

Regarding RS, it was overrepresented at 0-5 and 6-11 months, predominating in the younger group (Table 2). Bonferroni-adjusted pairwise comparisons showed significantly higher RS prevalence at 0-5 months than in all other groups. RS generally decreased with age, with significantly negative adjusted standardized residuals from 3 years onward. No significant pairwise differences were observed among children aged 3-10 years.

Concerning SS, it was underrepresented during the first year of life (Table 2). Bonferroni-adjusted pairwise comparisons indicated significantly lower SS prevalence in both infant groups compared with all subsequent age groups. The proportions of SS did not differ significantly among children aged 12-17 months, 18-23 months, and 2 years, but were significantly lower than in all older groups. At 3 years of age, SS was significantly overrepresented and became the predominant sleeping arrangement, reaching its highest prevalence among children aged 8-10 years. No significant differences were observed from 3 years onward, except between the 4-5- and 8-10-year groups.

### 3.2. Predictors of sleeping arrangements

Participants were regrouped into five age groups. BS was the reference sleeping arrangement in all regression models. Significant associations and statistical trends from the multivariable analysis are summarized in Table 3 (for complete results, see Supplementary Data).

**Table 3.** Variables that predict sleeping arrangements of mothers with children of different ages (0–10 years).

| **Variable** | **Categories** | **Infants** |  |  | **Toddlers**<br>(12-35mo) |  | **Preschool children**<br>(3-5y) |  | **School children**<br>(6-10y) |  |
|  |  | (0-5mo) | (6-11mo) |  |  |  |  |  |  |  |
|  |  | RS | SS | RS | SS | RS | SS | RS | SS | RS |
|---|---|---|---|---|---|---|---|---|---|---|
| **Maternal education** | School/high-school |  |  |  |  |  |  |  |  |  |
|  | *Complete college\** |  |  |  |  |  |  |  |  |  |
| **Family composition** | Extended |  |  |  |  |  |  |  |  |  |
|  | Single-mother |  |  |  |  |  |  |  |  |  |
|  | *Nuclear\** |  |  |  |  |  |  |  |  |  |
| **Number of children** |  |  |  |  |  |  |  |  |  |  |
| **Maternal sleep quality** | Severely poor |  |  |  |  |  |  |  |  |  |
|  | Moderately poor |  |  |  |  |  |  |  |  |  |
|  | Mildly poor |  |  |  |  |  |  |  |  |  |
|  | *Good\** |  |  |  |  |  |  |  |  |  |
| **Maternal naps** | Always |  |  |  |  |  |  |  |  |  |
|  | Frequently |  |  |  |  |  |  |  |  |  |
|  | *Never\** |  |  |  |  |  |  |  |  |  |
| **Maternal activities after child sleep onset** | Leisure |  |  |  |  |  |  |  |  |  |
|  | Paid work |  |  |  |  |  |  |  |  |  |
|  | Household chores |  |  |  |  |  |  |  |  |  |
|  | *Sleep\** |  |  |  |  |  |  |  |  |  |
| **Nighttime caregiving** | No nighttime awakenings |  |  |  |  |  |  |  |  |  |
|  | Partially shared |  |  |  |  |  |  |  |  |  |
|  | Equally shared |  |  |  |  |  |  |  |  |  |
|  | *Exclusively mother\** |  |  |  |  |  |  |  |  |  |
| **Child nighttime awakenings** |  |  |  |  |  |  |  |  |  |  |
| **Nighttime awakenings duration** | No nighttime awakenings |  |  |  |  |  |  |  |  |  |
|  | >30 min |  |  |  |  |  |  |  |  |  |
|  | 11-30 min |  |  |  |  |  |  |  |  |  |
|  | *5-10 min (0-35 mo)\** |  |  |  |  |  |  |  |  |  |
|  | *< 5 min (3-10y)\** |  |  |  |  |  |  |  |  |  |
| **Nighttime awakenings resettling methods** | No nighttime awakenings<sup>#</sup> |  |  |  |  |  |  |  |  |  |
|  | Verbal reassurance |  |  |  |  |  |  |  |  |  |
|  | Physical contact |  |  |  |  |  |  |  |  |  |
|  | *BF (0-35 mo); SM (3-10y)\** |  |  |  |  |  |  |  |  |  |
| **Type of feeding** | Formula + solid food |  |  |  |  |  |  |  |  |  |
|  | Solid food |  |  |  |  |  |  |  |  |  |
|  | *BF + solid food\** |  |  |  |  |  |  |  |  |  |

The table presents variables that were significantly associated with, or showed a trend toward association with, room-sharing (RS)  and solitary sleeping (SS) compared with bed-sharing (the reference category), based on logistic regression analyses. Reference categories for the independent variables are indicated in italics and with an asterisk (\*). Green cells indicate significant positive associations (β > 0, p < 0.05), and light green cells indicate positive trends (β > 0, p < 0.06). Orange cells indicate significant negative associations (β < 0, p < 0.05) and light orange cells indicate negative trends (β < 0, p < 0.06). <sup>#</sup>For the groups from 0-35 months, the variable ***nighttime awakening resettling methods***, the category of ***no nighttime awakenings*** also includes self-soothing. Models fit: for infants, (0-5mo): R<sup>2</sup> = 0.195 (Cox & Snell), 0.274 (Nagelkerke); Hosmer and Lemeshow Test χ<sup>2</sup> = 5.91; p=0.657; Omnibus Tests model χ<sup>2</sup> = 32.32. *p* = 0.040; (6-11mo): R<sup>2</sup> = 0.352 (Cox & Snell), 0.408 (Nagelkerke); Model χ<sup>2</sup> = 70.357, *p* = 0.030; toddlers: R<sup>2</sup> = 0.298 (Cox & Snell), 0.339 (Nagelkerke), Model χ<sup>2</sup> = 145.316, *p* = 0.0001; pre-school children: R<sup>2</sup> = 0.321 (Cox & Snell), 0.382 (Nagelkerke), Model χ<sup>2</sup> = 92.757, *p* = 0.0001; school children: R<sup>2</sup> = 0.364 (Cox & Snell), 0.471 (Nagelkerke); Model χ<sup>2</sup> = 100.904, *p* = 0.000. Abbreviations: BF (breastfeeding), SM (self-soothing); SS: solitary sleeping; RS: room-sharing.

#### 3.2.1. Infant group from 0-5 months

Exclusive breastfeeding (63.1%) and the combination of breastfeeding and infant formula (33.6%) were the most common feeding practices. Nighttime caregiving was most commonly shared equally by both parents (45.6%).

Given the low prevalence of SS, only RS and BS were compared. Relative to exclusive maternal nighttime caregiving, equally (β = 1.44; OR = 4.24; p = 0.017) and partially shared caregiving (β = 1.51; OR = 4.53; p = 0.026) were associated with higher odds of RS. Maternal leisure activities after child sleep onset was associated with lower odds of RS (β = −1.18; OR = 0.31; p = 0.029; Tables 3 and S1).

#### 3.2.2. Infant group from 6-11 months

Breastfeeding combined with solid foods predominated (88.9%). Breastfeeding was the most common resettling method (80.2%), and nighttime caregiving was exclusively provided by the mother (43.8%).

Higher odds of RS were associated with maternal paid work activities after infant sleep onset (β = 1.77; OR = 5.88; p = 0.020) and formula feeding combined with solid foods (β = 1.77; OR = 5.89; p = 0.024). Resettling through physical contact, compared with feeding, was associated with lower odds of RS (β = −2.06; OR = 0.13; p = 0.034; Tables 3 and S2).

#### 3.2.3. Toddlers (1 to 2 years old)

Regarding the type of feeding, breastfeeding with solid foods predominated (55.6%). Nighttime caregiving was exclusively maternal in 45.9% and equally shared by both parents in 28.0%. Nocturnal awakenings lasted 11-30 min in 42.2% of toddlers, with breastfeeding (55.6%) and verbal reassurance (21.0%) being the most common resettling method.

Severely poor maternal sleep quality was associated with lower odds of SS (β = −1.79; OR = 0.17; p = 0.0003), with a similar trend for mildly poor sleep quality (β = −0.82; OR = 0.44; p = 0.056; Tables 3 and S3). Higher odds of SS were associated with maternal leisure (β = 1.25; OR = 3.49; p = 0.002), paid work (β = 1.21; OR = 3.35; p = 0.014), and household chores activities (β = 0.92; OR = 2.52; p = 0.032), compared with sleeping after child sleep onset, and with awakenings lasting less than 5 min (β = 1.16; OR = 3.18; p = 0.004).

Compared with feeding, self-soothing or absence of nocturnal awakenings (β = 3.39; OR = 29.60; p = 0.004), verbal reassurance (β = 1.88; OR = 6.57; p < 0.0001), and physical contact from an adult (β = 1.17; OR = 3.21; p = 0.007) were associated with higher odds of SS. Solid food feeding was also associated with higher odds of SS (β = 0.91; OR = 2.49; p = 0.014). Also, self-soothing or absence of nocturnal awakenings (β = 3.18; OR = 24.12; p = 0.013) and verbal reassurance (β = 0.98; OR = 2.65; p = 0.029) were associated with higher odds of RS, compared with feeding as a resettling method.

Finally, lower maternal education showed a trend toward higher odds of RS (β = 0.60; OR = 1.82; p = 0.055).

#### 3.2.4. Preschool children (3 to 5 years old)

Caregiving was primarily maternal (35.1%) and equally shared by both parents in 25.4%, while 19.6% of children required no nighttime caregiving. Awakenings lasted less than 5 min in 55.4% of children, and self-soothing was the most common resettling method (47.9%).

Lower odds of SS were observed in single-mother compared with nuclear families (β = −1.37; OR = 0.26; p = 0.011), while a higher number of children was associated with higher odds of SS (β = 0.63; OR = 1.88; p = 0.028; Tables 3 and S4). Severely (β = −1.80; OR = 0.17; p = 0.012) and moderately poor maternal sleep quality (β = −1.86; OR = 0.16; p = 0.001) were associated with lower odds of SS compared with good maternal sleep quality.

Higher odds of SS were associated with maternal paid work activities after child sleep onset (β = 1.89; OR = 6.61; p = 0.000) and with awakenings lasting 11-30 min (β = 1.66; OR = 5.25; p = 0.039) or 5-10 min (β = 1.11; OR = 3.02; p = 0.027) compared with those lasting less than 5 min. Children without awakenings had lower odds of SS than those who self-soothed after awakening (β = −2.80; OR = 0.06; p = 0.020).

Regarding RS, severely (β = −2.98; OR = 0.05; p = 0.022) and moderately poor maternal sleep quality (β = −1.86; OR = 0.16; p = 0.012) were associated with lower odds of RS compared with good maternal sleep quality.

#### 3.2.5. School children (6 to 10 years old)

Nuclear and single-mother families accounted for 56.5% and 33.6% of the families, respectively. No nocturnal awakenings were reported in 47.5% of children, while 7.2% and 4.5% required physical contact and verbal reassurance to return to sleep, respectively. Nighttime care was primarily maternal in 28.7% of families and equally shared by both parents in 14.3%.

Lower odds of SS were observed in extended compared with nuclear families (β = −2.37; OR = 0.09; p = 0.002) and among mothers who always took naps compared with those who never did (β = −4.03; OR = 0.02; p < 0.001). Mothers who engaged in paid work after child sleep onset had higher odds of SS than those who went to sleep (β = 1.57; OR = 4.78; p = 0.046, Tables 3 and S5).

A higher number of nocturnal awakenings (β = −1.07; OR = 0.34; p = 0.024) and awakenings lasting 5-10 min compared with those lasting less than 5 min (β = −1.40; OR = 0.25; p = 0.044) were associated with lower odds of SS. Resettling through physical contact compared with self-soothing showed a similar trend (β = −1.72; OR = 0.18; p = 0.051).

No significant associations were observed for RS compared with BS.

## 4. Discussion

Main results indicate a developmental transition in sleep location: RS predominated in early infancy, gradually decreasing thereafter, whereas bedsharing had a non-linear evolution, being relatively more frequent during late infancy and toddlerhood, while SS was particularly low during the first year of life, with a turning point at 3 years, after which it gradually increased with age. Maternal activities after child sleep onset and the resettling method after child nighttime awakenings both predicted different sleeping arrangements in several groups.

### 4.1. General evolution of sleeping arrangements

#### 4.1.1. Bed-sharing

BS exhibited a non-linear age-related pattern, increasing from late infancy to toddlerhood, peaking at 18-23 months, and subsequently declining overall to its lowest prevalence at 8-10 years. Western studies have generally reported lower BS prevalence but similar age-related patterns [4, 23–26].

Specifically, during the first two years of life, BS was highly prevalent, ranging from 30-55%. In this regard, although the reported prevalence differs from that observed in our study, similar age-related patterns have been documented from the first months through the end of the first year of life [27]. Studies conducted in Brazil reported a prevalence of BS of nearly 50% at 3 months and approximately 45% at 12 months of age [9, 10]. Our findings are consistent with those reported for late infancy, whereas the prevalence observed during early infancy was lower. In addition, a relatively recent study conducted in Uruguay reported that during the first year of life, 55% of families practiced BS [11]. While we observed a relatively similar proportion during late infancy (47.5%), the prevalence was considerably lower during early infancy (31.8%). Differences in the way age groups were defined across studies may partly account for these discrepancies. Besides, sociodemographic differences across study populations, including the higher proportion of older mothers and mothers with complete college education, may have contributed to the observed differences, given the previously reported associations between these characteristics and BS [9, 28].

The highest prevalence of BS was observed at 18-23 months, when more than half of the families practiced this sleeping arrangement. By this developmental stage, most children have acquired several motor milestones [29] that may enable them to move independently into their parents’ bed. This increased motor autonomy could partly contribute to the high prevalence of BS observed at this age. Although we did not specifically assess reactive BS, previous research suggests that this sleeping arrangement may emerge as a parental response to children’s sleep problems [1].

From 3 years of age onward, the prevalence of BS showed an overall decline up to 10 years, with only a slight increase at 4-5 years. This increase coincides with the age at which the highest prevalence of BS was reported in a population from Switzerland [4]. Despite differences in prevalence across populations, a marked age-related decline in BS among school-aged children has been widely documented across diverse cultural settings [2, 4, 23]. The prevalence of BS among preschool children in the present study (approximately 30%) was higher than that reported in predominantly Western populations (around 10%), but lower than that described in Mexico and several Asian populations (around 70%) [2, 6, 7]. This intermediate prevalence may reflect, at least in part, Uruguay’s particular sociocultural context as a Latin American country with substantial historical Western cultural influence.

Taken together, these findings suggest that, despite similarities in the age-related patterns of BS across populations, its prevalence at different developmental stages varies considerably across sociocultural contexts.

#### 4.1.2. Room-sharing

RS without BS is widely recommended as a safe sleeping practice, particularly during early infancy, given the reported association between BS and sudden infant death syndrome [30].

In the present study, the prevalence of RS showed a marked age-related decline, with the highest prevalence observed during early infancy. The predominance of RS during early infancy is consistent with safe sleep recommendations, although parental motivations underlying this sleeping arrangement were not assessed in the present study. A similar age-related decline has been documented in Western populations [31, 32].

Beyond infancy, however, the age-related patterns of RS remain less well characterized. In line with the relative stability observed in our population during the preschool years, previous research has reported no age-related differences in sleep location during this developmental stage [6]. Among school-aged children, comparable proportions of RS have been reported in Chinese urban populations [33].

The distinct age-related patterns of RS and BS highlight the importance of analyzing them separately. Although both involve parent-child nocturnal proximity, their sleep-related and family characteristics differ [5, 31]. Combining them as co-sleeping may mask these patterns and associated factors.

#### 4.1.3. Solitary sleeping

SS was scarce in early infancy, showing a gradual increase during the first year, a plateau during toddlerhood, and a marked increase from 3 years onward, with the highest prevalence observed among older children. This age-related pattern is consistent with previous studies, although both the prevalence of SS and the ages at which these changes occur vary across populations [34–36].

Specifically, SS was practiced by less than 5% of children during early infancy and by around 10% during late infancy. Consistent with our findings, in a Brazilian population, approximately 6% of children were reported to sleep alone during the first year of life [9]. In contrast, over 30% of children sleep in their own bed as early as 2 months of age in populations from New Zealand and Australia, increasing to 60% by 3-5 months of age [36].

From 12 months to 2 years of age, the prevalence of SS remained relatively stable, and it became the most prevalent sleeping arrangement at 3 years of age, reaching a maximum among children aged 8-10 years. A similar age-related increase in SS was reported in a German longitudinal study comparing children at 1 year and 4-5 years of age [34], while similar proportions have been described among Canadian school-aged children [35].

Together, these findings suggest that the age-related increase in SS is common across populations, while the proportions and the timing of the transition toward SS may vary with sociocultural context.

### 4.2. Predictors of sleeping arrangements

Where children sleep in relation to their mothers is embedded within a broader family system in which parental beliefs and behaviors, family functioning, and child characteristics interact and may influence sleep-related practices [37]. From this perspective, our findings may be interpreted in relation to developmental stage, child sleep patterns, family composition, and nighttime family dynamics.

#### 4.2.1. Maternal activities after child sleep onset across all stages

Maternal activities after child sleep onset were the only variable associated with sleeping arrangements across all developmental stages. Specifically, early infancy was the only stage in which mothers who went to sleep after child sleep onset had higher odds of practicing RS rather than BS compared with mothers who engaged in leisure activities. In contrast, during late infancy, the opposite pattern was observed relative to mothers who engaged in paid work. In older age groups, mothers who went to sleep after child sleep onset had higher odds of practicing BS rather than SS.

To our knowledge, this variable has not previously been investigated as a predictor of sleeping arrangements. Previous studies have associated sleeping arrangements with maternal sleep patterns, nighttime caregiving behaviors, and emotional distress [38, 39]. Furthermore, mothers of infants redistribute their time among competing activities such as sleep, leisure, paid work, domestic work, and childcare [40]. Thus, maternal activities after child sleep onset may reflect the temporal organization of mother-child nighttime routines. The contrasting associations observed during early infancy and subsequent developmental stages may be related to maternity leave and its implications for sleep patterns [41], as well as adjustments in infant care and sleep routines in preparation for maternal return to work [42]. Alternatively, these differences may be related to infant sleep development, as the most pronounced changes in nighttime sleep consolidation occur during the first four months after childbirth [43].

Taken together, these findings provide novel evidence that the organization of maternal activities after child sleep onset is associated with where children sleep across all developmental stages.

#### 4.2.2. Nighttime family dynamics and feeding practices in infants and toddlers

During early infancy, exclusive maternal nighttime caregiving was associated with higher odds of BS compared with shared caregiving. This is coherent with previous findings associating shared daytime and nighttime caregiving responsibilities with SS [38] and co-sleeping with more negative coparenting [39]. Furthermore, parental involvement, bedtime practices, and family functioning have been identified as relevant dimensions of children’s sleep patterns [37].

During late infancy, physical contact as a resettling strategy was associated with higher odds of BS compared with feeding, whereas during toddlerhood, feeding was associated with higher odds of BS compared with physical contact or verbal reassurance. Together with this latter finding, when breastfeeding was still present in late infancy and toddlerhood, the odds of practicing BS were higher. These findings are consistent with the close relationship between breastfeeding and BS documented across populations [5], which led to the introduction of the term *breastsleeping* [44].

Our findings extend previous observations by highlighting the association between nighttime resettling strategies, feeding practices, and sleeping arrangements not only during infancy but also during toddlerhood. Furthermore, the distinct factors associated with sleeping arrangements during early and late infancy highlight the importance of considering these periods separately.

#### 4.2.3. Family composition in preschool and school children

Despite the limited cross-cultural evidence on sleeping arrangements among preschool-aged children [6, 7], particularly in Latin America, our findings highlight the relevance of family composition beyond infancy and toddlerhood.

Single-mother families with preschool-aged children and extended families with school-aged children had higher odds of practicing BS rather than SS. These findings are consistent with previous studies identifying family composition as a relevant factor in sleeping arrangements among school-aged [23] and younger children [45]. A longitudinal study spanning infancy to early childhood also reported higher BS prevalence among single mothers [24]. In extended families, space limitations may partly account for the observed association, as co-sleeping has previously been associated with lower family income, limited space, and larger families [46]. The absence of significant associations during earlier developmental stages may be related to the small number of single-mother and extended families in these age groups.

Preschool-aged children were also the only group in which the number of children was associated with sleeping arrangements, with a higher number of children predicting higher odds of SS. Similar associations have been reported across different ages [45, 47], including Italian children aged 5-9 years, among whom being an only child predicted co-sleeping rather than SS [47].

#### 4.2.4. Maternal and child sleep patterns

A higher number of child nocturnal awakenings predicted higher odds of practicing BS only among school children. This is consistent with previous findings showing that BS is associated with nocturnal awakenings across most ages during the first 10 years of life [46] and that in school children with bedtime problems, more frequent night wakings predicted persistent BS [47]. Together with this, the association between awakening duration and sleeping arrangements differed across developmental stages: longer awakenings were associated with higher odds of SS among preschool-aged children, but with higher odds of BS among school-aged children. Interestingly, in school-aged children, this finding converged with the association observed for resettling strategies, as physical contact showed a trend toward higher odds of BS.

These contrasting findings may reflect developmental differences in the underlying causes of nocturnal awakenings and family responses to them. Previous studies have linked BS in school-aged children to nocturnal awakenings, sleep anxiety [23, 33], and nighttime fears [47], suggesting that BS may occur reactively in response to nighttime distress or anxiety [48]. Thus, one possible interpretation of our findings is that, among school-aged children, some nocturnal awakenings may involve fear or anxiety and elicit proximity-seeking behaviors, with families responding by providing physical contact or allowing the child to share the parental bed. Consistent with this interpretation, [46] have described that developmental changes in attachment, cognitive processes, and nighttime fears may contribute to age-related variations in nocturnal awakenings and BS across childhood. In addition, physical comforting and autonomy-encouraging strategies have been described as not mutually exclusive, and the balance between them may be relevant to children’s sleep regulation [49].

Poor maternal sleep quality was associated with higher odds of BS rather than SS among toddlers and preschool-aged children. These findings are consistent with our previous analyses of the same study population, in which sleeping arrangements were associated with maternal sleep quality [19].

### 4.3. Limitations

Firstly, web-based surveys have inherent methodological limitations, including potential selection and reporting biases. Particularly, most mothers had completed college education, which is not representative of the general Uruguayan population. Furthermore, mothers with concerns about their own or their children’s sleep habits may have been more likely to complete the questionnaire. Other variables not assessed in the present study may also be associated with sleeping arrangements.

Finally, we did not assess changes in sleeping arrangements throughout the night or the underlying motivations for these arrangements. Future research should address these aspects and extend the scope of the present study to a more representative sample of the general population.

## 5. Conclusions

To our knowledge, this is the first study to characterize age-related patterns of different sleeping arrangements throughout the first decade of life and their associated factors in a Latin American population. Our findings suggest that sleeping arrangements in Uruguay exhibit characteristics of both Western and other Latin American populations, potentially reflecting the interplay between Western cultural influences and regional practices regarding parent-child nocturnal proximity. Furthermore, these findings highlight the importance of considering the cultural context, the child’s developmental stage, family composition, and family nocturnal dynamics when assessing sleep behaviors, not only during infancy but also throughout childhood.

## Data Availability Statement

All data produced in the present study are available upon reasonable request to the authors

## Declaration of generative AI and AI-assisted technologies in the manuscript preparation process

During the preparation of this manuscript, the authors used ChatGPT (OpenAI) to improve English grammar, clarity, and readability. All AI-generated suggestions were carefully considered by the authors, and only those that improved the language and wording without altering the scientific content or its interpretation were incorporated. The authors take full responsibility for the final content of the manuscript.

## References

1. Barry, E.S., Co-sleeping as a proximal context for infant development: The importance of physical touch. Infant Behav Dev, 2019. 57: p. 101385.

2. Huang, X.-n., et al., Co-sleeping and children’s sleep in China. Biological Rhythm Research, 2010. 41(3): p. 169–181.

3. Thoman, E.B., Co-sleeping, an ancient practice: issues of the past and present, and possibilities for the future. Sleep Med Rev, 2006. 10(6): p. 407–17.

4. Jenni, O.G., et al., A longitudinal study of bed sharing and sleep problems among Swiss children in the first 10 years of life. Pediatrics, 2005. 115(1 Suppl): p. 233–40.

5. Mileva-Seitz, V.R., et al., Parent-child bed-sharing: The good, the bad, and the burden of evidence. Sleep Med Rev, 2017. 32: p. 4–27.

6. Mindell, J.A., et al., Cross-cultural differences in the sleep of preschool children. Sleep Med, 2013. 14(12): p. 1283–9.

7. Zhang, Z., et al., Geocultural differences in preschooler sleep profiles and family practices: an analysis of pooled data from 37 countries. Sleep, 2025. 48(4).

8. Pease, A., et al., Changes in background characteristics and risk factors among SIDS infants in England: cohort comparisons from 1993 to 2020. BMJ Open, 2023. 13(10): p. e076751.

9. Santos, I.S., D.M. Mota, and A. Matijasevich, Epidemiology of co-sleeping and nighttime waking at 12 months in a birth cohort. J Pediatr (Rio J), 2008. 84(2): p. 114–22.

10. Santos, I.S., et al., Bed-sharing at 3 months and breast-feeding at 1 year in southern Brazil. J Pediatr, 2009. 155(4): p. 505–9.

11. Martínez, A., et al., Encuesta sobre colecho y lactancia materna en el Hospital Pediátrico - Centro Hospitalario Pereira Rossell (mayo - julio de 2021). Archivos de Pediatría del Uruguay, 2024. 95(2): p. e214.

12. Ngale, K.M., et al., Bed-sharing and risk of hospitalisation due to pneumonia and diarrhoea in infancy: the 2004 Pelotas Birth Cohort. J Epidemiol Community Health, 2013. 67(3): p. 245–9.

13. Nelson, E.A., et al., International Child Care Practices Study: infant sleeping environment. Early Hum Dev, 2001. 62(1): p. 43–55.

14. Bonilla, C., et al., Breast cancer risk and genetic ancestry: a case-control study in Uruguay. BMC Womens Health, 2015. 15: p. 11.

15. Sans, M., Anthropogenetics and the de-invisibilization of indigenous peoples in Uruguay and neighboring regions. Revista de Antropologia, 2026. 69: p. e222384.

16. Arocena, F., La contribución de los inmigrantes en Uruguay. Papeles de Identidad. Contar la investigación de frontera / Papeles del CEIC, 2012. 2009(2).

17. Da Costa, N. Non-Affiliated Believers and Atheists in the Very Secular Uruguay. Religions, 2020. 11, 50 DOI: 10.3390/rel11010050.

18. Mindell, J.A., et al., Relationship Between Child and Maternal Sleep: A Developmental and Cross-Cultural Comparison. J Pediatr Psychol, 2015. 40(7): p. 689–96.

19. Schwarzkopf, N., et al., Maternal sleep during the first ten years of the child’s life. Sleep Med, 2026. 138: p. 108677.

20. Shi, Y., et al., Relationship between neuropsychiatric symptoms and social support in older adults with mild behavioral impairment: a moderated mediation model. Sci Rep, 2025. 15(1): p. 32904.

21. Donald, S., *Chi-Square Test is Statistically Significant: Now What?* Practical Assessment, Research, and Evaluation, 2015. 20(1).

22. Madadizadeh, F. and M. Abdoli, Tutorial on Bonferroni Correction as a Post Hoc analysis of a Significant Chi-Squared test: A Methodological Guide in Food Science. Journal of Food Quality and Hazards Control, 2025. 12(4).

23. Cortesi, F., et al., Cosleeping and sleep behavior in Italian school-aged children. J Dev Behav Pediatr, 2004. 25(1): p. 28–33.

24. Okami, P., T. Weisner, and R. Olmstead, Outcome correlates of parent-child bedsharing: an eighteen-year longitudinal study. J Dev Behav Pediatr, 2002. 23(4): p. 244–53.

25. Gaylor, E.E., et al., A longitudinal follow-up study of young children’s sleep patterns using a developmental classification system. Behav Sleep Med, 2005. 3(1): p. 44–61.

26. Marakovitz, S.E., et al., Associations of preschool reactive bed-sharing with sociodemographic factors, sleep disturbance, and psychopathology. Child Adolesc Psychiatry Ment Health, 2023. 17(1): p. 62.

27. Nulty, A.K., et al., Directionality of the associations between bedsharing, maternal depressive symptoms, and infant sleep during the first 15 months of life. Sleep Health, 2022. 8(1): p. 39–46.

28. Colson, E.R., et al., Trends and factors associated with infant bed sharing, 1993-2010: the National Infant Sleep Position Study. JAMA Pediatr, 2013. 167(11): p. 1032–7.

29. Group, W.H.O.M.G.R.S., WHO Motor Development Study: windows of achievement for six gross motor development milestones. Acta Paediatr Suppl, 2006. 450: p. 86–95.

30. Marinelli, K.A., et al., An Integrated Analysis of Maternal-Infant Sleep, Breastfeeding, and Sudden Infant Death Syndrome Research Supporting a Balanced Discourse. J Hum Lact, 2019. 35(3): p. 510–520.

31. Teti, D.M., et al., Sleep arrangements, parent-infant sleep during the first year, and family functioning. Dev Psychol, 2016. 52(8): p. 1169–81.

32. Kanits, F., et al., Renewed Attention Needed for Prevention of Sudden Unexpected Death in Infancy in the Netherlands. Front Pediatr, 2021. 9: p. 757530.

33. Li, S., et al., Bed- and room-sharing in Chinese school-aged children: prevalence and association with sleep behaviors. Sleep Med, 2008. 9(5): p. 555–63.

34. Poulain, T., et al., Sleep Difficulties, Sleep Duration, and Sleeping Place in Early Childhood: A Longitudinal Study on Stability and Inter-Relations from 1 to 5 Years. Pediatr Rep, 2026. 18(3).

35. Laberge, L., et al., Development of sleep patterns in early adolescence. J Sleep Res, 2001. 10(1): p. 59–67.

36. Teng, A., et al., Infant and toddler sleep in Australia and New Zealand. J Paediatr Child Health, 2012. 48(3): p. 268–73.

37. Ragni, B., S. De Stasio, and D. Barni, Fathers and Sleep: A Systematic Literature Review of Bidirectional Links Between Paternal Factors and Children’s Sleep in the First Three Years of Life. Clin Neuropsychiatry, 2020. 17(6): p. 349–360.

38. Volkovich, E., et al., Mother-infant sleep patterns and parental functioning of room-sharing and solitary-sleeping families: a longitudinal study from 3 to 18 months. Sleep, 2018. 41(2).

39. Teti, D.M., et al., Infant sleep arrangements, infant-parent sleep, and parenting during the first six months post-partum. Infant Behav Dev, 2022. 69: p. 101756.

40. Smith, J.P. and R.I. Forrester, Association between breastfeeding and new mothers’ sleep: a unique Australian time use study. Int Breastfeed J, 2021. 16(1): p. 7.

41. Sinai, D. and L. Tikotzky, Infant sleep, parental sleep and parenting stress in families of mothers on maternity leave and in families of working mothers. Infant Behav Dev, 2012. 35(2): p. 179–86.

42. Okorn, A., et al., When Mothers are About to Return to Work After Maternity Leave: A Descriptive Study in the Netherlands. Birth, 2026.

43. Henderson, J.M., et al., Sleeping through the night: the consolidation of self-regulated sleep across the first year of life. Pediatrics, 2010. 126(5): p. e1081–7.

44. McKenna, J.J. and L.T. Gettler, There is no such thing as infant sleep, there is no such thing as breastfeeding, there is only breastsleeping. Acta Paediatr, 2016. 105(1): p. 17–21.

45. Schachter, F.F., et al., Cosleeping and sleep problems in Hispanic-American urban young children. Pediatrics, 1989. 84(3): p. 522–30.

46. Jenni, O.G. and B.B. O’Connor, Children’s sleep: an interplay between culture and biology. Pediatrics, 2005. 115(1 Suppl): p. 204–16.

47. Cortesi, F., et al., Cosleeping versus solitary sleeping in children with bedtime problems: child emotional problems and parental distress. Behav Sleep Med, 2008. 6(2): p. 89–105.

48. Palmer, C.A., et al., Co-Sleeping among School-Aged Anxious and Non-Anxious Children: Associations with Sleep Variability and Timing. J Abnorm Child Psychol, 2018. 46(6): p. 1321–1332.

49. Morrell, J. and M. Cortina-Borja, The developmental change in strategies parents employ to settle young children to sleep, and their relationship to infant sleeping problems, as assessed by a new questionnaire: the Parental Interactive Bedtime Behaviour Scale. Infant and Child Development, 2002. 11(1): p. 17–41.

