## Supplementary Tables for "From maternal proximity to independent sleep: how do mother-child sleeping arrangements and their determinants vary across the first decade of life?"

**Table S1.** **All variables that predict different sleeping arrangements of mothers with young infants (0–5 months).**

| **Variable** | **Variable**  **sub-category** | **B** | **Standard Error** | **Wald** | ***P*** | **OR** | **95% CI for OR** | |
| --- | --- | --- | --- | --- | --- | --- | --- | --- |
|  |  |  |  |  |  |  | ***Lower Bound*** | ***Upper Bound*** |
| **Mother´s age** |  | -0.05 | 0.05 | 1.07 | 0.301 | 0.95 | 0.86 | 1.05 |
| **Maternal education** | School/high School | -0.26 | 0.53 | 0.24 | 0.626 | 0.77 | 0.28 | 2.17 |
| **Number of children** |  | -0.13 | 0.34 | 0.15 | 0.695 | 0.88 | 0.46 | 1.69 |
| **Maternal sleep quality** | Severely poor | 0.91 | 0.90 | 1.01 | 0.316 | 2.48 | 0.42 | 14.58 |
|  | Moderately poor | 1.24 | 0.76 | 2.65 | 0.104 | 3.44 | 0.78 | 15.26 |
|  | Mildly poor | 0.75 | 0.81 | 0.87 | 0.350 | 2.12 | 0.44 | 10.28 |
| **Maternal naps** | Always | -0.53 | 0.57 | 0.87 | 0.352 | 0.59 | 0.19 | 1.80 |
|  | Frequently | -0.23 | 0.82 | 0.08 | 0.777 | 0.79 | 0.16 | 3.95 |
|  | Sometimes | -0.23 | 0.51 | 0.21 | 0.645 | 0.79 | 0.29 | 2.14 |
| **Maternal activities after child sleep onset** | **Leisure** | **-1.18** | **0.54** | **4.74** | **0.029** | **0.31** | **0.11** | **0.89** |
|  | Paid work | 0.74 | 0.93 | 0.63 | 0.43 | 2.09 | 0.34 | 12.81 |
|  | Household chores | -0.30 | 0.54 | 0.31 | 0.578 | 0.74 | 0.26 | 2.12 |
| **Nighttime caregiving** | No nighttime awakenings | 1.37 | 0.98 | 1.95 | 0.162 | 3.93 | 0.58 | 26.72 |
|  | **Partially shared** | **1.51** | **0.68** | **4.96** | **0.026** | **4.53** | **1.20** | **17.01** |
|  | **Equally shared** | **1.44** | **0.60** | **5.74** | **0.017** | **4.24** | **1.30** | **13.80** |
| **Child nighttime awakenings** |  | 0.21 | 0.19 | 1.19 | 0.276 | 1.24 | 0.84 | 1.81 |
| **Nighttime awakenings duration** | > 30 min | -0.64 | 0.57 | 1.28 | 0.258 | 0.53 | 0.17 | 1.60 |
|  | 11-30 min | -0.16 | 0.57 | 0.08 | 0.773 | 0.85 | 0.28 | 2.58 |
|  | < 5 min or without nighttime awakenings | 0.99 | 0.75 | 1.75 | 0.186 | 2.71 | 0.62 | 11.88 |
| **Child Sex** | Male | -0.21 | 0.41 | 0.26 | 0.610 | 0.81 | 0.36 | 1.82 |

Binomial logistic regression comparing room-sharing with bed-sharing (reference category) in the group of mothers with infant (0-5 months) children, showing all variables analyzed. Note that solitary sleeping group was not analyzed, as cases were too low (3.2%). Variables that were significant are written in bold letters. Reference categories for the independent variables were as follows: for maternal education, *complete* college; for maternal sleep quality, *good*; for maternal naps, never taking naps; for maternal activities after child sleep onset, *sleep*; for nighttime caregiving, *exclusively the mother*; for nighttime awakening duration, *5-10 minutes*; for child sex, *female*. **Model fit:** R² = 0.195 (Cox & Snell), 0.274 (Nagelkerke); Omnibus Tests model χ² = 32.32. p = 0.040; Hosmer and Lemeshow Test χ² = 5.91; p=0.657. **Abbreviations:** B, beta coefficient; CI, confidence interval; OR, odds ratio.

**Table S2.** **All variables that predict different sleeping arrangements of mothers with older infants (6-11 months).**

| **Variable** | **Variable**  **sub-category** | **B** | **Standard Error** | **Wald** | ***P*** | **OR** | **95% CI for OR** | |
| --- | --- | --- | --- | --- | --- | --- | --- | --- |
|  |  |  |  |  |  |  | ***Lower Bound*** | ***Upper Bound*** |
| **Solitary sleeping *versus* bed-sharing** | | | | | | | | |
| **Mother´s age** |  | 0.02 | 0.08 | 0.04 | 0.837 | 1.02 | 0.87 | 1.18 |
| **Maternal education** | School/Highschool | 0.43 | 0.78 | 0.29 | 0.588 | 1.53 | 0.33 | 7.11 |
| **Paid working hours** |  | -0.09 | 0.10 | 0.76 | 0.383 | 0.92 | 0.75 | 1.11 |
| **Number of children** |  | -0.94 | 0.62 | 2.30 | 0.129 | 0.39 | 0.12 | 1.32 |
| **Maternal sleep quality** | Severely poor | 1.40 | 1.59 | 0.78 | 0.379 | 4.05 | 0.18 | 91.20 |
|  | Moderately poor | 0.80 | 1.39 | 0.33 | 0.563 | 2.23 | 0.15 | 33.68 |
|  | Mildly poor | 1.82 | 1.36 | 1.80 | 0.180 | 6.19 | 0.43 | 88.83 |
| **Maternal naps** | Always | 1.51 | 0.90 | 2.80 | 0.094 | 4.53 | 0.77 | 26.57 |
|  | Frequently | -0.38 | 1.54 | 0.06 | 0.803 | 0.68 | 0.03 | 14.02 |
|  | Sometimes | 0.75 | 0.70 | 1.14 | 0.287 | 2.11 | 0.54 | 8.31 |
| **Maternal activities after child sleep onset** | Leisure | -0.35 | 0.77 | 0.21 | 0.649 | 0.71 | 0.16 | 3.19 |
|  | Paid work | -1.50 | 1.39 | 1.15 | 0.283 | 0.22 | 0.02 | 3.44 |
|  | Household chores | -0.34 | 0.80 | 0.18 | 0.674 | 0.71 | 0.15 | 3.45 |
| **Nighttime caregiving** | No nighttime awakenings | -0.18 | 1.37 | 0.02 | 0.897 | 0.84 | 0.06 | 12.17 |
|  | Partially shared | -0.44 | 0.80 | 0.31 | 0.580 | 0.64 | 0.14 | 3.07 |
|  | Equally shared | -0.78 | 0.85 | 0.85 | 0.357 | 0.46 | 0.09 | 2.42 |
| **Child nighttime awakenings** |  | -0.36 | 0.27 | 1.75 | 0.186 | 0.70 | 0.41 | 1.19 |
| **Nighttime awakenings duration** | > 30 min | 0.51 | 1.37 | 0.14 | 0.711 | 1.66 | 0.11 | 24.31 |
|  | 11-30 min | 0.62 | 0.95 | 0.43 | 0.514 | 1.86 | 0.29 | 11.94 |
|  | < 5 min or without nighttime awakenings | 0.80 | 0.75 | 1.13 | 0.287 | 2.22 | 0.51 | 9.62 |
| **Nighttime awakenings resettling methods** | Self-soothing or without nighttime awakenings* | - | - | - | - | - | - | - |
|  | Verbal reassurance | 0.73 | 1.20 | 0.37 | 0.543 | 2.07 | 0.20 | 21.74 |
|  | Physical contact | 0.64 | 0.90 | 0.51 | 0.476 | 1.90 | 0.32 | 11.15 |
| **Type of feeding** | Formula + solid food | -0.17 | 1.19 | 0.02 | 0.890 | 0.85 | 0.08 | 8.82 |
| **Child Sex** | Male | 1.12 | 0.65 | 2.99 | 0.084 | 3.06 | 0.86 | 10.89 |
| **Room-sharing *versus* bed-sharing** | | | | | | | | |
| **Mother´s age** |  | -0.07 | 0.06 | 1.52 | 0.218 | 0.93 | 0.84 | 1.04 |
| **Maternal education** | School/Highschool | -0.57 | 0.60 | 0.89 | 0.345 | 0.57 | 0.18 | 1.84 |
| **Paid working hours** |  | 0.01 | 0.06 | 0.06 | 0.801 | 1.01 | 0.91 | 1.13 |
| **Number of children** |  | 0.56 | 0.35 | 2.54 | 0.111 | 1.75 | 0.88 | 3.47 |
| **Maternal sleep quality** | Severely poor | -0.34 | 0.90 | 0.15 | 0.703 | 0.71 | 0.12 | 4.13 |
|  | Moderately poor | 0.56 | 0.72 | 0.61 | 0.436 | 1.75 | 0.43 | 7.17 |
|  | Mildly poor | -0.94 | 0.73 | 1.68 | 0.195 | 0.39 | 0.09 | 1.62 |
| **Maternal naps** | Always | 0.89 | 0.79 | 1.26 | 0.262 | 2.42 | 0.52 | 11.39 |
|  | Frequently | 1.36 | 0.91 | 2.27 | 0.132 | 3.90 | 0.66 | 22.98 |
|  | Sometimes | 0.49 | 0.49 | 1.01 | 0.314 | 1.63 | 0.63 | 4.22 |
| **Maternal activities after child sleep onset** | Leisure | 0.20 | 0.52 | 0.15 | 0.696 | 1.23 | 0.44 | 3.40 |
|  | **Paid work** | **1.77** | **0.76** | **5.39** | **0.020** | **5.88** | **1.32** | **26.27** |
|  | Household chores | 0.47 | 0.59 | 0.63 | 0.426 | 1.60 | 0.50 | 5.12 |
| **Nighttime caregiving** | No nighttime awakenings | -0.64 | 1.18 | 0.30 | 0.584 | 0.53 | 0.05 | 5.26 |
|  | Partially shared | -0.37 | 0.63 | 0.35 | 0.552 | 0.69 | 0.20 | 2.35 |
|  | Equally shared | 0.52 | 0.54 | 0.93 | 0.335 | 1.69 | 0.58 | 4.86 |
| **Child nighttime awakenings** |  | -0.04 | 0.19 | 0.04 | 0.850 | 0.97 | 0.67 | 1.39 |
| **Nighttime awakenings duration** | > 30 min | 0.19 | 0.94 | 0.04 | 0.842 | 1.21 | 0.19 | 7.55 |
|  | 11-30 min | 0.80 | 0.58 | 1.88 | 0.170 | 2.23 | 0.71 | 6.97 |
|  | < 5 min or without nighttime awakenings | 0.92 | 0.54 | 2.87 | 0.090 | 2.50 | 0.87 | 7.21 |
| **Nighttime awakenings resettling methods** | Self-soothing or without nighttime awakenings | 1.62 | 0.90 | 3.26 | 0.071 | 5.06 | 0.87 | 29.34 |
|  | Verbal reassurance | -1.01 | 1.22 | 0.69 | 0.405 | 0.36 | 0.03 | 3.95 |
|  | **Physical contact** | **-2.06** | **0.97** | **4.48** | **0.034** | **0.13** | **0.02** | **0.86** |
| **Tye of feeding** | **Formula + solid food** | **1.77** | **0.79** | **5.07** | **0.024** | **5.89** | **1.26** | **27.51** |
| **Child Sex** | Male | -0.10 | 0.44 | 0.05 | 0.823 | 0.91 | 0.39 | 2.13 |

Multinomial logistic regression in the group of mothers of infants aged 6–11 months, showing all variables analyzed. The reference category for the dependent variable was *bed-sharing*. Variables that were significant are written in bold letters. Reference categories for the independent variables were as follows: for maternal education, *complete* college; for family composition, nuclear family; for maternal sleep quality, *good*; for maternal naps, never taking naps; for maternal activities after child sleep onset, *sleep*; for nighttime caregiving, *exclusively the mother*; for nighttime awakenings duration, *5-10 minutes*; nighttime awakenings resettling methods, *feeding*; for type of feeding, *breastfeeding + solid food*; for child sex, female. Data from the category indicated with an asterisk (*) were not included because it had low cell counts, potentially leading to unstable parameter estimates, large standard errors, and wide confidence intervals. **Model fit:** R² = 0.35 (Cox & Snell), 0.41(Nagelkerke); Model χ² = 70.36, p = 0.030. **Abbreviations:** B, beta coefficient; CI, confidence interval; OR, odds ratio.

**Table S3.** **All variables that predict different sleeping arrangements of mothers with toddlers (1 to 2 years).**

| **Variable** | **Variable**  **sub-category** | **B** | **Standard Error** | **Wald** | ***P*** | **OR** | **95% CI for OR** | |
| --- | --- | --- | --- | --- | --- | --- | --- | --- |
|  |  |  |  |  |  |  | ***Lower Bound*** | ***Upper Bound*** |
| **Solitary sleeping *versus* bed-sharing** | | | | | | | | |
| **Mother´s age** |  | -0.03 | 0.03 | 1.14 | 0.285 | 0.97 | 0.91 | 1.03 |
| **Maternal education** | School/Highschool | -0.13 | 0.36 | 0.13 | 0.719 | 0.88 | 0.44 | 1.78 |
| **Paid working hours** |  | 0.07 | 0.05 | 2.68 | 0.101 | 1.08 | 0.99 | 1.18 |
| **Family composition** | Extended | 0.66 | 0.61 | 1.15 | 0.283 | 1.93 | 0.58 | 6.43 |
|  | Single-mother | 0.94 | 0.62 | 2.25 | 0.134 | 2.55 | 0.75 | 8.67 |
| **Number of children** |  | -0.20 | 0.21 | 0.89 | 0.346 | 0.82 | 0.54 | 1.24 |
| **Maternal sleep quality** | **Severely poor** | **-1.79** | **0.60** | **9.00** | **0.003** | **0.17** | **0.05** | **0.54** |
|  | Moderately poor | -0.60 | 0.44 | 1.85 | 0.174 | 0.55 | 0.23 | 1.30 |
|  | **Mildly poor** | **-0.82** | **0.43** | **3.64** | **0.056** | **0.44** | **0.19** | **1.02** |
| **Maternal naps** | Always | 0.53 | 0.52 | 1.05 | 0.306 | 1.70 | 0.62 | 4.66 |
|  | Frequently | 1.13 | 0.72 | 2.47 | 0.116 | 3.08 | 0.76 | 12.52 |
|  | Sometimes | 0.02 | 0.31 | 0.01 | 0.941 | 1.02 | 0.55 | 1.89 |
| **Maternal activities after child sleep onset** | **Leisure** | **1.25** | **0.41** | **9.20** | **0.002** | **3.49** | **1.56** | **7.81** |
|  | **Paid work** | **1.21** | **0.49** | **6.03** | **0.014** | **3.35** | **1.28** | **8.81** |
|  | **Household chores** | **0.92** | **0.43** | **4.57** | **0.032** | **2.52** | **1.08** | **5.88** |
| **Nighttime caregiving** | No nighttime awakenings | -0.92 | 0.61 | 2.31 | 0.129 | 0.40 | 0.12 | 1.31 |
|  | Partially shared | -0.39 | 0.40 | 0.94 | 0.332 | 0.68 | 0.31 | 1.49 |
|  | Equally shared | 0.38 | 0.33 | 1.32 | 0.251 | 1.46 | 0.77 | 2.79 |
| **Child nighttime awakenings** |  | 0.03 | 0.11 | 0.08 | 0.781 | 1.03 | 0.84 | 1.27 |
| **Nighttime awakenings duration** | > 30 min | -0.25 | 0.88 | 0.08 | 0.777 | 0.78 | 0.14 | 4.34 |
|  | 11-30 min | -0.47 | 0.34 | 1.96 | 0.161 | 0.62 | 0.32 | 1.21 |
|  | **< 5 min or without nighttime awakenings** | **1.16** | **0.40** | **8.38** | **0.004** | **3.18** | **1.45** | **6.96** |
| **Nighttime awakenings resettling methods** | **Self-soothing or without nighttime awakenings** | **3.39** | **1.17** | **8.34** | **0.004** | **29.60** | **2.97** | **294.89** |
|  | **Verbal reassurance** | **1.88** | **0.43** | **19.26** | **0.000** | **6.57** | **2.84** | **15.24** |
|  | **Physical contact** | **1.17** | **0.43** | **7.23** | **0.007** | **3.21** | **1.37** | **7.49** |
| **Type of feeding** | **Solid food** | **0.91** | **0.37** | **6.02** | **0.014** | **2.49** | **1.20** | **5.15** |
| **Child Sex** | Male | -0.28 | 0.28 | 0.99 | 0.320 | 0.76 | 0.43 | 1.31 |
| **Room-sharing *versus* bed-sharing** | | | | | | | | |
| **Mother´s age** |  | -0.02 | 0.03 | 0.50 | 0.479 | 0.98 | 0.93 | 1.04 |
| **Maternal education** | **School/Highschool** | **0.60** | **0.31** | **3.68** | **0.055** | **1.82** | **0.99** | **3.35** |
| **Paid working hours** |  | -0.01 | 0.04 | 0.08 | 0.785 | 0.99 | 0.91 | 1.07 |
| **Family composition** | Extended | -0.57 | 0.82 | 0.48 | 0.488 | 0.57 | 0.11 | 2.84 |
|  | Single-mother | 0.45 | 0.63 | 0.51 | 0.476 | 1.57 | 0.46 | 5.39 |
| **Number of children** |  | -0.07 | 0.21 | 0.11 | 0.744 | 0.93 | 0.62 | 1.40 |
| **Maternal sleep quality** | Severely poor | -0.78 | 0.55 | 2.04 | 0.153 | 0.46 | 0.16 | 1.34 |
|  | Moderately poor | -0.62 | 0.45 | 1.97 | 0.161 | 0.54 | 0.22 | 1.28 |
|  | Mildly poor | -0.24 | 0.42 | 0.31 | 0.579 | 0.79 | 0.34 | 1.82 |
| **Maternal naps** | Always | 0.12 | 0.50 | 0.06 | 0.810 | 1.13 | 0.42 | 3.00 |
|  | Frequently | 0.19 | 0.81 | 0.06 | 0.813 | 1.21 | 0.25 | 5.97 |
|  | Sometimes | 0.11 | 0.30 | 0.13 | 0.720 | 1.11 | 0.62 | 1.99 |
| **Maternal activities after child sleep onset** | Leisure | 0.00 | 0.35 | 0.00 | 0.996 | 1.00 | 0.51 | 1.97 |
|  | Paid work | -0.42 | 0.47 | 0.80 | 0.371 | 0.66 | 0.26 | 1.66 |
|  | Household chores | 0.14 | 0.37 | 0.15 | 0.703 | 1.15 | 0.56 | 2.35 |
| **Nighttime caregiving** | No nighttime awakenings | -0.93 | 0.62 | 2.24 | 0.135 | 0.39 | 0.12 | 1.34 |
|  | Partially shared | -0.21 | 0.37 | 0.33 | 0.564 | 0.81 | 0.39 | 1.67 |
|  | Equally shared | -0.23 | 0.34 | 0.47 | 0.495 | 0.79 | 0.41 | 1.54 |
| **Child nighttime awakenings** |  | 0.14 | 0.10 | 1.89 | 0.169 | 1.15 | 0.94 | 1.41 |
| **Nighttime awakenings duration** | > 30 min | -0.79 | 1.03 | 0.58 | 0.447 | 0.46 | 0.06 | 3.45 |
|  | 11-30 min | -0.47 | 0.32 | 2.24 | 0.135 | 0.63 | 0.34 | 1.16 |
|  | < 5 min or without nighttime awakenings | 0.46 | 0.39 | 1.36 | 0.244 | 1.58 | 0.73 | 3.40 |
| **Nighttime awakenings resettling methods** | **Self-soothing or without nighttime awakenings** | **3.18** | **1.28** | **6.18** | **0.013** | **24.12** | **1.96** | **296.49** |
|  | **Verbal reassurance** | **0.98** | **0.45** | **4.80** | **0.029** | **2.65** | **1.11** | **6.35** |
|  | Physical contact | 0.70 | 0.44 | 2.49 | 0.114 | 2.01 | 0.84 | 4.81 |
| **Type of feeding** | Solid food | 0.06 | 0.38 | 0.02 | 0.875 | 1.06 | 0.51 | 2.23 |
| **Child Sex** | Male | -0.11 | 0.27 | 0.17 | 0.680 | 0.89 | 0.52 | 1.53 |

Multinomial logistic regression in the group of mothers with toddlers (1-2 years), showing all variables analyzed. The reference category for the dependent variable was *bed-sharing*. Variables that had a statistical tendency (p < 0.06) or were significant are written in bold letters. Reference categories for the independent variables were as follows: for maternal education, *complete* college; for family composition, nuclear family; for maternal sleep quality, *good*; for maternal naps, never taking naps; for maternal activities after child sleep onset, *sleep*; for nighttime caregiving, *exclusively the mother*; for nighttime awakenings duration, *5-10 minutes*; nighttime awakenings resettling methods, *feeding*; for type of feeding, *breastfeeding + solid food*; for child sex, *female.* **Model fit:** R² = 0.30 (Cox & Snell), 0.34 (Nagelkerke); Model χ² = 145.32, p = 0.001, **Abbreviations:** B, beta coefficient; CI, confidence interval; OR, odds ratio.

**Table S4.** **All variables that predict different sleeping arrangements of mothers** **with preschool children (3-5 years).**

| **Variable** | **Variable**  **sub-category** | **B** | **Standard Error** | **Wald** | ***P*** | **OR** | **95% CI for OR** | |
| --- | --- | --- | --- | --- | --- | --- | --- | --- |
|  |  |  |  |  |  |  | ***Lower Bound*** | ***Upper Bound*** |
| **Solitary sleeping *versus* bed-sharing** | | | | | | | | |
| **Mother´s age** |  | -0.02 | 0.04 | 0.39 | 0.530 | 0.98 | 0.91 | 1.05 |
| **Maternal education** | School/Highschool | -0.38 | 0.44 | 0.72 | 0.395 | 0.69 | 0.29 | 1.63 |
| **Paid working hours** |  | 0.08 | 0.07 | 1.14 | 0.286 | 1.08 | 0.94 | 1.25 |
| **Family composition** | Extended | 0.76 | 1.34 | 0.33 | 0.568 | 2.14 | 0.16 | 29.30 |
|  | **Single-mother** | **-1.37** | **0.53** | **6.55** | **0.011** | **0.26** | **0.09** | **0.73** |
| **Number of children** |  | **0.63** | **0.29** | **4.83** | **0.028** | **1.88** | **1.07** | **3.29** |
| **Maternal sleep quality** | **Severely poor** | **-1.80** | **0.72** | **6.30** | **0.012** | **0.17** | **0.04** | **0.67** |
|  | **Moderately poor** | **-1.86** | **0.57** | **10.67** | **0.001** | **0.16** | **0.05** | **0.48** |
|  | Mildly poor | -0.58 | 0.61 | 0.90 | 0.342 | 0.56 | 0.17 | 1.85 |
| **Maternal naps** | Always | -0.59 | 0.76 | 0.59 | 0.444 | 0.56 | 0.13 | 2.49 |
|  | Frequently | -0.87 | 0.87 | 0.99 | 0.319 | 0.42 | 0.08 | 2.32 |
|  | Sometimes | -0.66 | 0.42 | 2.54 | 0.111 | 0.52 | 0.23 | 1.16 |
| **Maternal activities after child sleep onset** | Leisure | 0.59 | 0.55 | 1.18 | 0.278 | 1.81 | 0.62 | 5.29 |
|  | **Paid work** | **1.89** | **0.50** | **14.08** | **0.000** | **6.61** | **2.47** | **17.74** |
|  | Household chores | 0.76 | 0.49 | 2.42 | 0.120 | 2.14 | 0.82 | 5.58 |
| **Nighttime caregiving** | No nighttime awakenings | -0.60 | 0.50 | 1.45 | 0.228 | 0.55 | 0.21 | 1.46 |
|  | Partially shared | -0.70 | 0.51 | 1.91 | 0.167 | 0.50 | 0.19 | 1.34 |
|  | Equally shared | -0.47 | 0.51 | 0.84 | 0.358 | 0.63 | 0.23 | 1.70 |
| **Child nighttime awakenings** |  | 0.05 | 0.23 | 0.05 | 0.832 | 1.05 | 0.67 | 1.65 |
| **Nighttime awakenings duration** | **11-30 min** | **1.66** | **0.80** | **4.26** | **0.039** | **5.25** | **1.09** | **25.37** |
|  | **5-10 min** | **1.11** | **0.50** | **4.86** | **0.027** | **3.02** | **1.13** | **8.09** |
|  | No nighttime awakenings | 1.75 | 1.21 | 2.09 | 0.148 | 5.76 | 0.54 | 62.01 |
| **Nighttime awakenings resettling methods** | **No nighttime awakenings** | **-2.80** | **1.21** | **5.37** | **0.020** | **0.06** | **0.01** | **0.65** |
|  | Verbal reassurance | 0.15 | 0.91 | 0.03 | 0.872 | 1.16 | 0.19 | 6.91 |
|  | Physical contact | -0.59 | 0.42 | 2.00 | 0.157 | 0.55 | 0.24 | 1.26 |
| **Child Sex** | Male | 0.05 | 0.37 | 0.02 | 0.889 | 1.05 | 0.51 | 2.19 |
| **Room-sharing *versus* bed-sharing** | | | | | | | | |
| **Mother´s age** |  | -0.04 | 0.06 | 0.38 | 0.538 | 0.97 | 0.86 | 1.08 |
| **Maternal education** | School/Highschool | -0.02 | 0.61 | 0.00 | 0.970 | 0.98 | 0.30 | 3.22 |
| **Paid working hours** |  | -0.08 | 0.11 | 0.56 | 0.455 | 0.92 | 0.75 | 1.14 |
| **Family composition** | Extended | 1.28 | 1.58 | 0.66 | 0.416 | 3.61 | 0.16 | 79.43 |
|  | Single-mother | -1.54 | 0.89 | 3.00 | 0.083 | 0.21 | 0.04 | 1.23 |
| **Number of children** |  | 0.55 | 0.37 | 2.15 | 0.142 | 1.73 | 0.83 | 3.57 |
| **Maternal sleep quality** | **Severely poor** | **-2.98** | **1.30** | **5.24** | **0.022** | **0.05** | **0.00** | **0.65** |
|  | **Moderately poor** | **-1.86** | **0.74** | **6.33** | **0.012** | **0.16** | **0.04** | **0.66** |
|  | Mildly poor | -0.66 | 0.77 | 0.73 | 0.393 | 0.52 | 0.12 | 2.34 |
| **Maternal naps** | Always | 0.07 | 0.92 | 0.01 | 0.938 | 1.07 | 0.18 | 6.47 |
|  | Frequently | -0.79 | 1.42 | 0.31 | 0.579 | 0.46 | 0.03 | 7.38 |
|  | Sometimes | -0.41 | 0.60 | 0.46 | 0.497 | 0.66 | 0.20 | 2.16 |
| **Maternal activities after child sleep onset** | Leisure | 1.12 | 0.69 | 2.60 | 0.107 | 3.05 | 0.79 | 11.83 |
|  | Paid work | 0.74 | 0.68 | 1.19 | 0.275 | 2.10 | 0.55 | 8.01 |
|  | Household chores | -1.78 | 1.15 | 2.40 | 0.121 | 0.17 | 0.02 | 1.60 |
| **Nighttime caregiving** | No nighttime awakenings | -0.34 | 0.72 | 0.23 | 0.635 | 0.71 | 0.17 | 2.92 |
|  | Partially shared | -0.59 | 0.72 | 0.67 | 0.413 | 0.56 | 0.14 | 2.27 |
|  | Equally shared | -0.82 | 0.75 | 1.22 | 0.270 | 0.44 | 0.10 | 1.90 |
| **Child nighttime awakenings** |  | 0.46 | 0.33 | 1.97 | 0.160 | 1.58 | 0.83 | 3.00 |
| **Nighttime awakenings**  **duration** | 11-30 min | 0.94 | 1.13 | 0.69 | 0.405 | 2.56 | 0.28 | 23.39 |
|  | 5-10 min | 0.35 | 0.76 | 0.21 | 0.649 | 1.41 | 0.32 | 6.22 |
|  | No nighttime awakenings | 0.73 | 1.57 | 0.22 | 0.641 | 2.08 | 0.10 | 45.06 |
| **Nighttime awakenings**  **resettling methods** | No nighttime awakenings | -0.92 | 1.57 | 0.34 | 0.560 | 0.40 | 0.02 | 8.68 |
|  | Verbal reassurance | 1.22 | 1.13 | 1.16 | 0.282 | 3.38 | 0.37 | 31.16 |
|  | Physical contact | 0.37 | 0.59 | 0.39 | 0.531 | 1.45 | 0.46 | 4.60 |
| **Child Sex** | Male | 0.21 | 0.53 | 0.16 | 0.690 | 1.24 | 0.44 | 3.51 |

Multinomial logistic regression in the group of mothers with preschool children (3-5 years), showing all variables analyzed. The reference category for the dependent variable was *bed-sharing*. Variables that were significant are written in bold letters. Reference categories for the independent variables were as follows: for maternal education, *complete* college; for family composition, nuclear family; for maternal sleep quality, *good*; for maternal naps, never taking naps; for maternal activities after child sleep onset, *sleep*; for nighttime caregiving, *exclusively the mother*; for nighttime awakenings duration, < *5 minutes*; nighttime awakenings resettling methods, *self-soothing*; for child sex, female. **Model fit:** R² = 0.32 (Cox & Snell), 0.38 (Nagelkerke); Model χ² = 92.76, p = 0.000, **Abbreviations:** B, beta coefficient; CI, confidence interval; NW, night awakening; OR, odds ratio.

**Table S5****.** **All variables that predict different sleeping arrangements of mothers with school children (6-10 years).**

| **Variable** | **Variable**  **sub-category** | **B** | **Standard Error** | **Wald** | ***P*** | **OR** | **95% CI for OR** | |
| --- | --- | --- | --- | --- | --- | --- | --- | --- |
|  |  |  |  |  |  |  | ***Lower Bound*** | ***Upper Bound*** |
| **Solitary sleeping *versus* bed-sharing** | | | | | | | | |
| **Mother´s age** |  | 0.06 | 0.05 | 1.56 | 0.212 | 1.06 | 0.97 | 1.16 |
| **Maternal education** | School/Highschool | 0.08 | 0.56 | 0.02 | 0.891 | 1.08 | 0.36 | 3.23 |
| **Paid working hours** |  | -0.09 | 0.11 | 0.64 | 0.425 | 0.92 | 0.75 | 1.13 |
| **Family composition** | **Extended** | **-2.37** | **0.78** | **9.34** | **0.002** | **0.09** | **0.02** | **0.43** |
|  | Single-mother | -0.68 | 0.60 | 1.29 | 0.256 | 0.51 | 0.16 | 1.64 |
| **Number of children** |  | 0.63 | 0.45 | 1.96 | 0.162 | 1.87 | 0.78 | 4.49 |
| **Maternal sleep quality** | Severely poor | -0.29 | 0.92 | 0.10 | 0.751 | 0.75 | 0.12 | 4.54 |
|  | Moderately poor | -0.32 | 0.66 | 0.24 | 0.622 | 0.72 | 0.20 | 2.61 |
|  | Mildly poor | 0.61 | 0.74 | 0.68 | 0.410 | 1.84 | 0.43 | 7.90 |
| **Maternal naps** | **Always** | **-4.03** | **1.11** | **13.22** | **0.000** | **0.02** | **0.00** | **0.16** |
|  | Frequently* | - | - | - | - | - | - | - |
|  | Sometimes | -0.87 | 0.55 | 2.49 | 0.114 | 0.42 | 0.14 | 1.23 |
| **Maternal activities after child sleep onset** | Leisure | -0.08 | 0.76 | 0.01 | 0.917 | 0.92 | 0.21 | 4.06 |
|  | **Paid work** | **1.57** | **0.78** | **3.99** | **0.046** | **4.78** | **1.03** | **22.19** |
|  | Household chores | -0.41 | 0.58 | 0.50 | 0.480 | 0.67 | 0.22 | 2.06 |
| **Nighttime caregiving** | No nighttime awakenings | 0.15 | 0.60 | 0.06 | 0.805 | 1.16 | 0.36 | 3.72 |
|  | Partially shared | -0.74 | 0.80 | 0.86 | 0.353 | 0.48 | 0.10 | 2.29 |
|  | Equally shared | 0.64 | 0.85 | 0.57 | 0.452 | 1.89 | 0.36 | 9.98 |
| **Child nighttime awakenings** |  | **-1.07** | **0.48** | **5.08** | **0.024** | **0.34** | **0.14** | **0.87** |
| **Nighttime awakenings duration** | 11-30 min | -0.23 | 0.95 | 0.06 | 0.806 | 0.79 | 0.12 | 5.14 |
|  | **5-10 min** | **-1.40** | **0.70** | **4.05** | **0.044** | **0.25** | **0.06** | **0.97** |
|  | No nighttime awakenings | -1.20 | 1.19 | 1.01 | 0.316 | 0.30 | 0.03 | 3.13 |
| **Nighttime awakenings resettling methods** | No nighttime awakenings | -0.55 | 1.22 | 0.20 | 0.651 | 0.58 | 0.05 | 6.33 |
|  | Verbal reassurance | -0.15 | 1.47 | 0.01 | 0.916 | 0.86 | 0.05 | 15.22 |
|  | **Physical contact** | **-1.72** | **0.88** | **3.81** | **0.051** | **0.18** | **0.03** | **1.01** |
| **Child Sex** | Male | 0.10 | 0.49 | 0.04 | 0.841 | 1.10 | 0.42 | 2.90 |
| **Room-sharing *versus* bed-sharing** | | | | | | | | |
| **Mother´s age** |  | -0.01 | 0.06 | 0.01 | 0.940 | 1.00 | 0.88 | 1.13 |
| **Maternal education** | School/Highschool | 0.46 | 0.75 | 0.37 | 0.542 | 1.58 | 0.36 | 6.95 |
| **Paid working hours** |  | 0.07 | 0.16 | 0.21 | 0.649 | 1.07 | 0.79 | 1.45 |
| **Family composition** | Extended | -0.72 | 1.14 | 0.40 | 0.525 | 0.49 | 0.05 | 4.51 |
|  | Single-mother | 0.36 | 0.84 | 0.19 | 0.667 | 1.43 | 0.28 | 7.40 |
| **Number of children** |  | -0.66 | 0.69 | 0.92 | 0.338 | 0.52 | 0.14 | 1.99 |
| **Maternal sleep quality** | Severely poor | 0.31 | 1.28 | 0.06 | 0.810 | 1.36 | 0.11 | 16.86 |
|  | Moderately poor | -0.90 | 1.03 | 0.76 | 0.382 | 0.41 | 0.05 | 3.05 |
|  | Mildly poor | 1.69 | 1.00 | 2.86 | 0.091 | 5.39 | 0.76 | 38.02 |
| **Maternal naps** | Always | -2.35 | 1.55 | 2.29 | 0.130 | 0.10 | 0.01 | 2.00 |
|  | Frequently* | ~~-~~ | ~~-~~ | ~~-~~ | ~~-~~ | ~~-~~ | ~~-~~ | ~~-~~ |
|  | Sometimes | -0.66 | 0.76 | 0.75 | 0.385 | 0.52 | 0.12 | 2.29 |
| **Maternal activities after child sleep onset** | Leisure | -0.68 | 1.08 | 0.40 | 0.527 | 0.51 | 0.06 | 4.20 |
|  | Paid work | 0.08 | 1.14 | 0.01 | 0.942 | 1.09 | 0.12 | 10.16 |
|  | Household chores | -0.87 | 0.86 | 1.01 | 0.315 | 0.42 | 0.08 | 2.28 |
| **Nighttime caregiving** | No nighttime awakenings | 0.04 | 0.81 | 0.00 | 0.966 | 1.04 | 0.21 | 5.02 |
|  | Partially shared | -0.74 | 1.17 | 0.39 | 0.531 | 0.48 | 0.05 | 4.78 |
|  | Equally shared | -0.76 | 1.22 | 0.39 | 0.532 | 0.47 | 0.04 | 5.09 |
| **Child nighttime awakenings** |  | -0.69 | 0.68 | 1.01 | 0.314 | 0.50 | 0.13 | 1.92 |
| **Nighttime awakenings duration** | 11-30 min | 0.70 | 1.26 | 0.31 | 0.579 | 2.01 | 0.17 | 23.58 |
|  | 5-10 min | -0.71 | 0.99 | 0.52 | 0.472 | 0.49 | 0.07 | 3.42 |
|  | No nighttime awakenings | 1.07 | 1.62 | 0.44 | 0.509 | 2.92 | 0.12 | 70.06 |
| **Nighttime awakenings resettling methods** | No nighttime awakenings | -2.29 | 1.56 | 2.16 | 0.142 | 0.10 | 0.01 | 2.15 |
|  | Verbal reassurance* | - | - | - | - | - | - | - |
|  | Physical contact | -0.56 | 1.19 | 0.22 | 0.637 | 0.57 | 0.06 | 5.87 |
| **Child Sex** | Male | -0.14 | 0.70 | 0.04 | 0.840 | 0.87 | 0.22 | 3.44 |

Multinomial logistic regression in the group of mothers with school children (6-10 years), showing all variables analyzed. The reference category for the dependent variable was *bed-sharing*. Variables that had a statistical tendency (p < 0.06) or were significant are written in bold letters. Reference categories for the independent variables were as follows: for maternal education, *complete* college; for family composition, nuclear family; for maternal sleep quality, *good*; for maternal naps, never taking naps; for maternal activities after child sleep onset, *sleep*; for nighttime caregiving, *exclusively the mother*; for nighttime awakenings duration, < *5 minutes*; nighttime awakenings resettling methods, *self-soothing*; for child sex, female. Data from categories indicated with an asterisk (*) were not included because they had low cell counts, potentially leading to unstable parameter estimates, large standard errors, and wide confidence intervals. **Model fit:** R² = 0.36 (Cox & Snell), 0.47 (Nagelkerke); Model χ² = 100.90, p = 0.001. **Abbreviations:** B, beta coefficient; CI, confidence interval; NW, night awakening; OR, odds ratio.
